# Association of a personalized lifestyle intervention program with brain volume preservation and lower disability in multiple sclerosis (MS): a study using the corpus callosum index as a surrogate MRI marker

**DOI:** 10.64898/2026.12.15.26369494

**Authors:** Mariaan Jaftha, Susan J van Rensburg, Ronald van Toorn, Merlisa C Kemp, Clint Johannes, Martin Kidd, Penelope Engel-Hills

## Abstract

**Background:** Brain volume loss is an important predictor of disability progression in MS. Lifestyle-related factors have been associated with improved disease outcomes, but their relationship with long-term preservation of brain volume remains uncertain.

**Aim:** To investigate whether participants in a Pathology-supported genetic testing (PSGT)-guided lifestyle Program was associated with preservation of brain volume and reduced disability in people with multiple sclerosis (pwMS), using the corpus callosum index (CCI) as a surrogate MRI marker of brain volume.

**Methods:** This cross-sectional case-controlled MRI study included 21 females with clinically confirmed MS and 21 age-matched female controls. Thirteen pwMS had followed a PSGT-guided lifestyle intervention program for more than 10 years, while eight had not. The CCI was calculated from sagittal MR images as a surrogate measure of brain volume. Disability was assessed using the Expanded Disability Status Scale (EDSS). Associations between CCI and EDSS were examined, and CCI values were compared between the study groups.

**Results:** CCI was significantly inversely associated with disability in pwMS (P< 0.001), indicating that lower brain volume was associated with greater neurological disability. Mean CCI values in pwMS who had followed the PSGT program (0.422) were similar to those of the controls (0.435; p=0.58). In contrast, pwMS who had not followed the program demonstrated significantly lower CCI values (0.341) than controls (p<0.001). Participants following the PSGT Program also had significantly lower EDSS scores than those not following the program (median 2.0 vs 4.8, p<0.001). Longitudinal clinical records showed stable or favorable disability trajectories over more than 10 years among participants who adhered to the Program.

**Conclusion:** In this observational study, participation in a long-term PSGT-guided lifestyle intervention Program was associated with preservation of brain volume, as measured by the CCI, and lower disability in pwMS. The strong inverse relationship between CCI and EDSS supports the utility of the CCI as a practical surrogate marker of neurodegeneration in MS.

## Introduction

Multiple sclerosis (MS) is a neurological disorder that causes disability in some, but not all, people diagnosed with this condition (Swank and Goodwin 2003; Tremlett et al. 2012; van Rensburg et al. 2021a; Jaftha et al. 2024). Disability in MS is associated with accelerated brain volume loss over time (Marciniewicz et al. 2019; De Stefano et al. 2016). While normal aging shows volume loss after age 40 of about 0.1% to 0.4% per year (Enzinger et al. 2005; Hedman et al. 2012; Narayanan et al. 2020; Markov et al. 2022), in MS it may range from 0.5% to 1.35% annually (Andravizou et al. 2019; Magon et al. 2020; Uher et al. 2019). The loss of brain cells is attributed to “smoldering inflammation”, a generalized oxidative degenerative process associated with pro-inflammatory cytokines, which occurs over and above relapses and active lesions on MRI (Cagol et al. 2022). This has been called “the real MS” (Giovannoni et al. 2022), or smoldering-associated worsening (Scalfari et al. 2024). Atrophy of gray- and white matter in specific brain areas, including the insula, the anterior cingulate, and the hypothalamus, is associated with debilitating fatigue, rated as one of the most disabling symptoms in people with MS (pwMS) (Hanken et al. 2014; Broch et al. 2023).

Published studies have shown over many years that not all pwMS experience disability over their lifetimes (Swank and Goodwin 2003; Pittock et al. 2004; van Rensburg et al. 2006a; Sayao et al. 2007; Reese et al. 2009; Tremlett et al. 2012; Fabis-Pedrini et al. 2018; Jaftha et al. 2024; Guo et al. 2025); therefore, it has been argued that not all pwMS experience smoldering inflammation (Scalfari et al. 2024). Several studies have used brain volume MRI to investigate the potential of lifestyle interventions to mitigate neurodegeneration and preserve function in MS (Bos et al. 2026; Wills et al. 2024; Jakimovski et al. 2019; Wills and Probst 2024). Bos et al. (2026) examined the difference between predicted and chronological age associated with disease-associated factors. Furthermore, our own research has identified specific risk factors associated with genetic and epigenetic impacts, using a Pathology-supported genetic testing (PSGT) Program (described in Box 1), while elimination of these risks resulted in lower disability (Johannes et al. 2023) and smaller white matter lesion volumes on MRI (Jaftha et al. 2024) assessed after more than 10 years. In Table 1, published evidence is presented to show that these specific factors influence brain volumes not only in MS, but in the general population as well.

**Table 1.** Evidence that the identified risk factors for MS disability (Jaftha et al. 2024) are associated with myelin dysfunction and brain volume loss in MS and in the general population.

| **DEFICIENCIES** | **REFERENCES** |
|---|---|
| Vitamin D deficiency | Galus et al. 2025; Lee et al. 2021; Annweiler et al. 2014; Terock et al. 2022; |
| Iron deficiency | Herbert et al. 2018; Choi et al. 2019; Omori et al. 2024; Beydoun et al. 2021 |
| Vit B12/folate deficiency | Prieur et al. 2017; Bou Ghanem et al. 2024; You et al. 2021; Chang et al. 2017; Tangney et al. 2011; Vogiatzoglou et al. 2008 |
| Antioxidants (fruits/veg) deficiency | Jensen et al. 2021 |
| Unsaturated oils (low intake) | Loong et al. 2023; Wite et al. 2014; Saxby et al. 2024; Johannes et al. 2023 |
| Exercise (sedentary lifestyle) | Block et al. 2023; Negaresh et al. 2021; Mokhtarzade et al. 2022; Raji et al. 2024; Erickson et al. 2011; Colcombe et al. 2006; Safaeipour et al. 2026 |
| **AGGRAVATORS** |  |
| Chronic infections (e.g. EBV) | van Rensburg et al. 2025; Zivadinov et al. 2016 |
| Smoking (active and passive) | Alshehri et al. 2023; Zivadinov et al. 2009; Lie et al. 2022; Romero et al. 2015; Linli et al. 2023 |
| Allergies/Food sensitivity | Jones 1953; Fakih et al. 2019; Reese et al. 2009; Wahls et al. 2021 |
| Oxidative stress /toxins/pollution | Sachdev 2005; Canning et al. 2025; Balboni et al. 2022 |
| Saturated fat (high intake) | Matura et al. 2021; Swank 1991 |
| Stress/anxiety | Bremner 2006; Weygandt et al. 2016; Miller et al. 2021; |

While the accelerated brain volume loss in MS is documented, rates of atrophy are not similar in all pwMS (Temmerman et al. 2022). For example, in a study by De Stefano et al. (2016), the percentage brain volume change (PBVC) of all participants is shown, and while the average PBVC of pwMS was −0.51%±0.27% compared to −0.27%±0.15% in healthy controls, it is evident that many of the pwMS had brain volume changes over more than 10 years similar to the controls. Brain volume atrophy rates have been assessed in clinical trials for treatment comparisons of disease-modifying therapies (DMTs) (Zivadinov et al. 2024a); however, errors in imaging, processing, and biological confounders provide technical- and subject-related barriers for translation of brain atrophy to real-world application in individual subjects (Zivadinov et al. 2024b; Sastre-Garriga et al. 2017). Therefore, there remains a need for practical, rapid methods to assess brain volume in research studies. The corpus callosum index (CCI) may bridge this gap. The CCI has been investigated as a tool to measure brain volume, since whole brain atrophy is associated significantly with thinning of the corpus callosum (CC) on MRI (Figuera et al. 2007; Yaldizli et al. 2010). Measuring the genu, midbody, and splenium of the CC allows calculation of the CCI (Fig. 1), which is a reliable surrogate measure of brain volume (Figueira et al. 2007). The CCI is a straightforward measurement that can be computed in a matter of minutes without the need for costly processing power, specialized software, or in-depth knowledge of neuroanatomy (Figueira et al. 2007). Measurements of the CCI in MS shows excellent inter-rater reliability and intra-rater reproducibility, yielding intraclass correlation coefficients greater than 0.90 across raters with varying levels of radiological experience (Granberg et al. 2015; Van Schependom et al. 2016). The CCI is also significantly inversely associated with disability in MS (Sugijono et al. 2020; Ajitomi et al. 2022).

**Figure 1.**
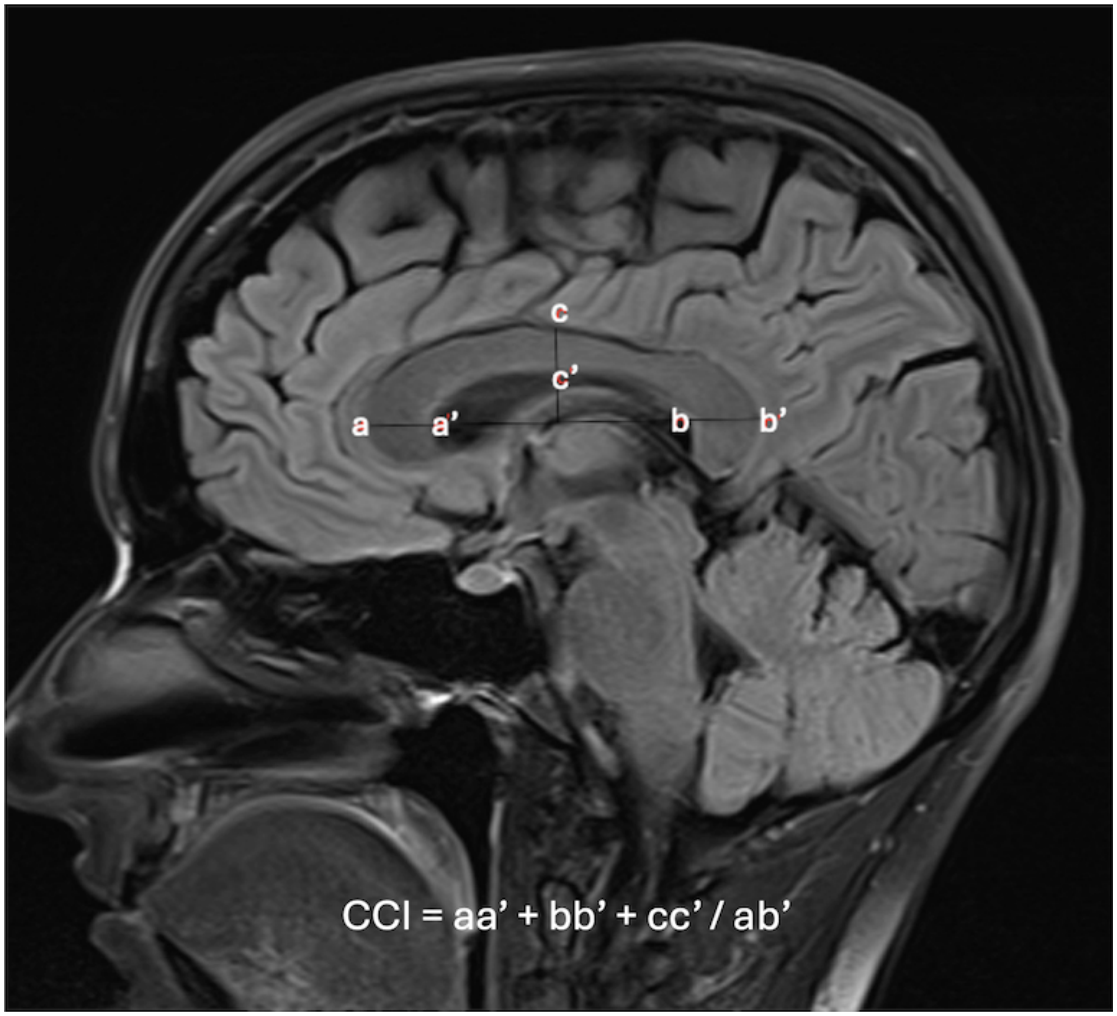
Calculating the corpus callosum index from MRI. The CCI is obtained by summing the thicknesses of the genu, body, and the splenium (aa’ + bb’ + cc’), then dividing by the anterior-posterior length of the CC (ab’) (Figueira et al. 2007). The measurements are in mm. The MRI of a Control subject was used with consent.

We have previously published an MRI study of brain volumes, including the CCI, comparing two MS Cases: one who had followed the PSGT Program for 15 years and one who had not followed the Program. The brain volume and thickness of the CC in the person following the Program were significantly better preserved compared to the person not following the Program (van Rensburg et al. 2021b). In the present study, we repeated this comparison in two additional Cases (Fig. 2) and have now also extended the number of Cases to 21 and calculated the CCI for all participants.

**Figure 2.**
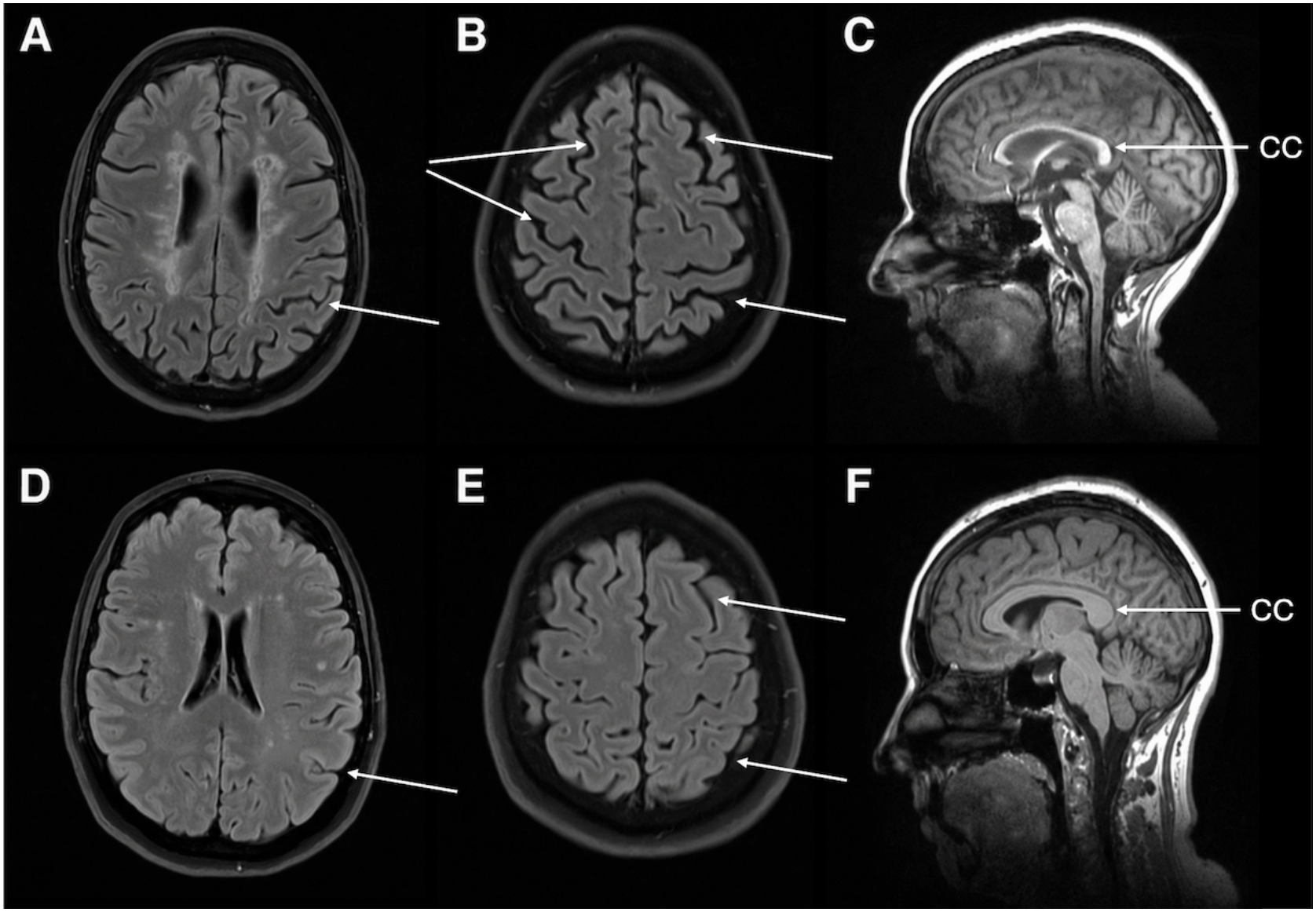
Comparative MRIs in two women with MS. A and D: Axial T2 FLAIR MRI at the level of the lateral ventricles demonstrating multiple hyperintense periventricular white matter lesions in both cases, consistent with a diagnosis of MS. B and E: 3D T1-weighted axial MRI demonstrating brain volume differences. **Case 1** (A-C) was in her 50s at MRI, with a disease duration of 6 years. The MRI demonstrates sulcal dilatation, reduced gyral volume, and thinning of the CC. Case 1 had not followed the PSGT Program and had an EDSS of 7.0 at MRI. **Case 2** (D-F) was in her 60s at MRI, with a disease duration of 16 years. The MRI demonstrates maintained sulcal proportions, gyral volume, and CC thickness. Case 2 had followed the PSGT Program for 14 years and had an EDSS of 1.0 at MRI. The CCI was 0.356 in Case 1 and 0.453 in Case 2. Clinical data are shown in Table 3.

We hypothesize that long-term adherence to a PSGT Program (Box 1) would be associated with preservation of brain volume, reflected by higher CCI values, and with lower disability scores in pwMS. Additionally, we hypothesize that CCI would correlate with disability severity, supporting its utility as a practical MRI biomarker of neurodegeneration.

## Methods

### Study participants and MRI procedures

This MRI study is a case-control sub-study of a cross-sectional study conducted at Stellenbosch University since 1996, which recruited 281 pwMS to investigate iron dysregulation in MS (Kotze et al. 2006). Subsequently, more research studies were performed to investigate the putative genetic and environmental causes of disability progression in MS (Johannes et al. 2023). The present study randomly included 25 females with MS and 25 Controls without neurological symptoms who had demographic, biochemical, and lifestyle data, for 3-T MRI at the Cape University Body Imaging Centre (CUBIC), University of Cape Town. According to a standard statistical method to calculate sample size (Jaftha et al. 2024), the number to be included was 25 MS and 25 controls, as previously reported (Johannes et al. 2023). Of these, 3 pwMS and 4 controls did not sign consent for an MRI due to claustrophobia or illness, and one did not fulfil the inclusion criteria, leaving 21 pwMS and 21 Controls for the study. Inclusion criteria were non-smoking females, aged 34-71 years, with neurologically confirmed MS according to the McDonald 2001 criteria (McDonald et al. 2001). Exclusion criteria were other neurological diseases (e.g. neuromyelitis optica, acute disseminated encephalomyelitis, meningitis or epilepsy), any factors contrary to having an MRI scan (e.g. mechanical devices, metal fragments etc.), smoking-related medical pathologies such as chronic obstructive pulmonary disease; uncontrolled hypertension, diabetes, or previous cardiac/neurological conditions.

Demographic data recorded were age at MRI, disease duration (years with MS), MS subtype, and medication (Table 2). Disease-modifying treatment (DMT) was Interferon-β in 8 of the pwMS; since the pwMS commenced the Program more than 10 years previously, more recent DMTs were not prescribed at that time. The pwMS voluntarily decided whether to implement the recommendations to follow the PSGT Program (Box 1) or not. Of the 21 pwMS, 13 had followed the Program for 10 years or longer, while 8 had not followed the Program. Two of the pwMS who did not follow the Program were recruited from their General Practitioners. The two groups were age-matched and similar regarding socioeconomic status, education, access to healthcare, and adherence to medical treatment.

**Table 2.** Clinical data of 21 pwMS and 21 Controls who had 3-T MRI assessments.

| **Parameter** | **PwMS on PSGT Program for >10 years** |  | **All pwMS (n=21)** | **Controls (n=21)** |
|  | **YES** | **NO** |  |  |
|---|---|---|---|---|
| Females n | 13 | 8 | 21 | **21** |
| Age at MRI: years, range | 34-65 | 40-71 | 34-71 | 25-72 |
| Disease duration: years, mean (range) | 17.5 (11-29) | 13.6 (3-27) | 16.0 (3-29) | NA |
| MS Subtype: RR | 13 | 5 | 18 | NA |
| MS Subtype: SP | 0 | 3 | 3 | NA |
| DMT n (%) | 3 (23%) | 5 (62.5%) | 8 | NA |
| Untreated n (%) | 10 (77%) | 3 (37.5%) | 13 | NA |
| BMI kg/m<sup>2</sup>, mean (range) | 25.2 (21.5-28.7) | 25.6 (19.1-31.9) | 25.3 (19.1-31.9) | 27.7 (21.4-43) |
| Smokers n | 0 | 0 | 0 | 0 |
| Previous smokers n | 4 | 1 | 5 | 2 |
| Passive smokers n | 4 | 4 | 8 | 7 |
| Fruits/veg>5: days/week, mean (range) | 5 (0-7) | 4 (0-7) | 4.7 (0-7) | 3.9 (0-7) |
| EDSS, median (range)**\*** | 2 (1-3.5) | 4.8 (1-8) | 3.1 (1-8) | NA |

**\***EDSS significantly different between groups: median (range) 2 (1-3.5) vs 4.8 (1-8); p < 0.01.
All other data were similar between groups.
RR= relapsing-remitting; SP=secondary progressive; DMT = disease-modifying therapy (Interferon β); Fruits/veg>5**:** days/week = More than 5 fruits and/or vegetables: days per week; NA= not applicable

### MRI Study Design

The MRI procedures, including the scanning sequences, were previously described in van Rensburg et al. (2021b) as well as Jaftha et al. (2024). Briefly, images were acquired on a 3-T Siemens Magnetom Skyra scanner using a standard 32-channel transmit-receive (RF) head coil. The protocol included the following sequences: Fluid Attenuated Inversion Recovery (FLAIR) in axial and sagittal planes, Proton Density (PD), T2 (in coronal plane), Magnetization Prepared Rapid Gradient Echo (MPRAGE), Susceptibility Weighted Imaging (SWI), Diffusion Tensor Imaging (DTI), and Readout SEgmentation Of Long Variable Echo-trains (Resolve) images. MRI 3D T1 axial measurements of brain volumes of two MS Cases were published previously (van Rensburg et al. 2021b). In the present study, an independent collaborator oversaw the image analyses carried out by the radiographer, who had no prior knowledge of the subjects’ participation or which treatment they received.

### Calculation of the Corpus Callosum Index (CCI)

In **Figure 1**, a sagittal MR image of one of the Controls illustrates the calculation of the CCI

### Ethics

This study was a collaborative investigation between Stellenbosch University (SU), the University of Cape Town (UCT) and the Cape Peninsula University of Technology (CPUT) in the Western Cape, South Africa. Ethics approval was granted by the Faculty of Medicine and Health Sciences Research Ethics Committee of the SU (references N07/09/203, S19/06/111 and N09/08/224) and the Faculty of Health and Wellness Sciences Research Ethics Committee of CPUT (reference no: CPUT/HW-REC 2019/H27). As a postgraduate project, the study was conducted according to the code of ethics of the World Medical Association (Declaration of Helsinki 2013). All study participants gave signed informed consent for MRI and for their data to be used for a research publication. In addition, the two MS Cases shown in Fig. 2 gave signed informed consent for their MRIs to be published.

### Diagnosis and Disability assessments

All participants with MS had been diagnosed according to the 2001 McDonald et al. diagnostic criteria before entering the study. To ensure diagnostic accuracy and minimise the possibility of misclassification, the diagnosis of each participant was subsequently reviewed and confirmed by the study neurologist. Disability was assessed using the Expanded Disability Status Scale (EDSS) (Kurtzke 1983). EDSS assessments were performed by a clinician and were available at multiple time points for participants who had participated in the longitudinal PSGT research studies. These assessments were used to quantify neurological disability and to examine changes in disability over time. For participants who had been diagnosed before entering the PSGT study, baseline disability status was inferred from the available neurological reports; subsequent EDSS values represent documented clinical assessment. For the cross-sectional analysis, the EDSS score closest to the MRI assessment was used to examine the relationship between disability and the CCI. Longitudinal EDSS measurements were also reviewed in participants who had followed the PSGT Program for 10 years and longer to describe disability trajectories over time. All participants were in remission when their EDSS scores were measured, so that their scores reflected the residual disability when not in a relapse.

### Biochemical analysis

Blood was taken for biochemistry testing between 09h00 and 10h30 to standardize for diurnal variation. Laboratory analysis was performed by an accredited pathology laboratory as reported previously (Davis et al. 2014; van Rensburg et al. 2021b), and a list of the tests is shown in Box 1. These tests are used as biomarkers of disease outcome to achieve blood values within the Decision Values range (Box 1). We have previously demonstrated how these values have led to improved disability outcomes (van Rensburg et al. 2021b, Johannes et al. 2023, Jaftha et al. 2024). Genetic tests of variants related to metabolic pathways were performed as reported previously (Johannes et al. 2023) to explain abnormal blood test results and augment lifestyle interventions. The genetic test results of the present study will be reported elsewhere.

### Disability changes over time in pwMS who had followed the PSGT Program

MS research at Stellenbosch University originated because of the discovery of iron deficiency in pwMS (Rooney et al. 1999). As far as we are aware, we are the only research group that has investigated iron deficiency as a risk factor for MS, following ethical clearance in 1996 (Johannes et al. 2023). Our publications have consistently verified that iron supplementation in pwMS who are iron deficient, together with personalized lifestyle interventions for mitigating the other risk factors shown in Box 1, produced improved disease outcomes. Since the observational design of these studies precludes definitive causal inference, the question arose whether brain volume measurements in the present study, without baseline CCI values, could provide more evidence to estimate the value of lifestyle intervention in MS disease outcomes. However, it was not possible to determine the CCI from the outset, since some of the study participants enrolled in the PSGT study before digital MRIs became available in clinical practice in 2011 (scans were previously on X-ray plates), and baseline scans are not kept on private radiology systems for longer than about 10 years. What we do have is blood test results and EDSS assessments, which were performed at times of sequential research projects. Since the CCI is significantly inversely associated with the EDSS (Fig. 3), it was assumed that the longitudinal measurements of the EDSS over time (Fig. 5) may serve as a surrogate for the CCI.

**Figure 3.**
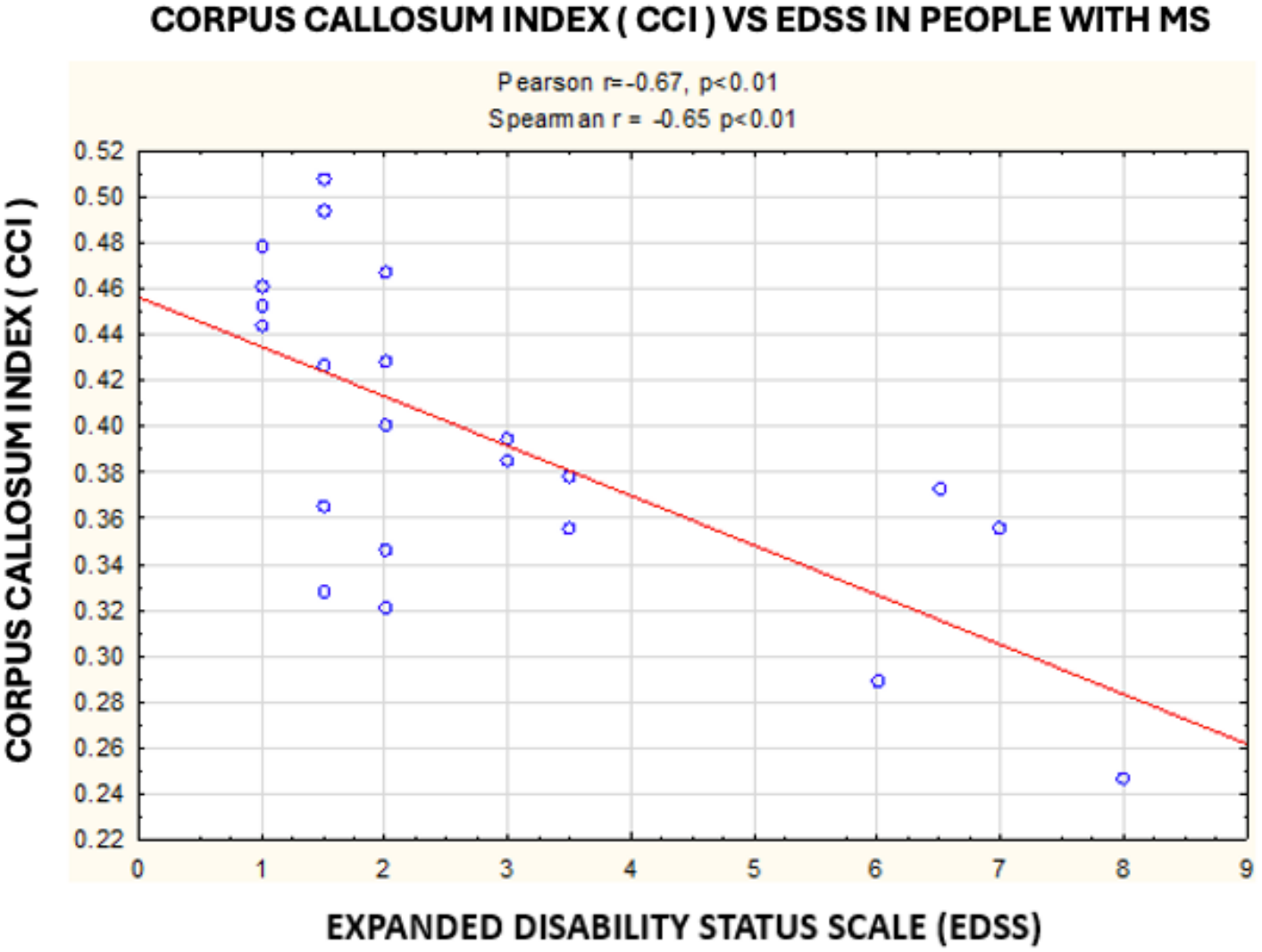
Significant inverse association of the Corpus callosum index (CCI) with the Expanded disability status scale (EDSS) in pwMS (p<0.001)

### Statistical analysis

Statistical analyses were performed using Statistica™ version 13.4.0.14. Differences in CCI and EDSS parameters between study groups were tested using one-way analysis of variance (ANOVA). Normality was assessed by inspecting normal probability plots and was, in all cases, found to be acceptable. Levene’s test was done to test for homogeneity of variance, and in cases where it did not hold, the Welch test was also done. However, the outcome of the Welch test was the same as for the F-test of the ANOVA, so only the ANOVA result was reported. Pearson correlations were reported to test for relationships between CCI and EDSS.

A 5% significance level (p<0.05) was used as a guideline for statistical significance.

## Results

The study included 21 women with MS and 21 age-matched Controls without neurological symptoms. The MS participants were divided into two groups according to whether they had followed the PSGT-guided lifestyle intervention for 10 years or longer (n=13) or had not followed the Program (n=8). The mean age at MRI was similar between the two MS groups, while disease duration was also comparable. Disability, assessed using the EDSS, was significantly lower in participants who had followed the PSGT Program. The results are presented in the following sequence: (1) comparison of brain volume and CCI in two illustrative cases; (2) the relationship between CCI and disability; (3) comparison of CCI between MS participants and healthy controls; (4) associations of CCI and disability with age, disease duration, and BMI; and (5) longitudinal changes in disability among participants who had followed the PSGT Program for 10 years or longer.

### 1. Comparative study of two MS Cases

**Table 3.** Clinical data of Cases 1 and 2.

|  |  | CASE 1 (A, B, C) | CASE 2 (D, E, F) |
|---|---|---|---|
| Disability status: | EDSS at MRI 2018 | 7.0 (wheelchair bound) | 1.0 (no neurological defects) |
| Demographic data | Year of diagnosis | 2012 | 2002 |
|  | MS Subtype | SP | RR |
| Corpus Callosum | Genu | 0.78 cm | 1.61 cm |
|  | midbody | 0.51 cm | 1.02 cm |
|  | splenium | 0.95 cm | 1.42 cm |
|  | CCI | 0.356 | 0.453 |

### 2. EDSS and CCI

In the whole group of pwMS, the EDSS was significantly inversely associated with the CCI (p<0.001) (Fig. 3). The individual parts of the CCI were also significantly inversely associated with the EDSS: the genu (r= -0.63, p<0.01), the midbody (r= -0.56, p<0.01), and the splenium (r= -0.59, p<0.01).

### 3. CCI in pwMS vs Controls

The CCI did not differ significantly between Controls (CCI mean 0.435; range 0.351-0.510) and the pwMS who had followed the PSGT Program for ≥ 10 years (CCI mean 0.422; range 0.346-0.508; p=0.58), whereas pwMS who did not follow the Program had significantly lower CCI values (CCI mean 0.341; range 0.247-0.461) than the Controls (p<0.001).

### 4. Disease Duration, Age, EDSS and BMI

There was no significant difference between the mean disease duration of pwMS following the Program (17.36 yrs) and those not following the Program (13.63 yrs; p=0.24). In the whole group of pwMS (n=21), the EDSS was significantly associated with the age at MRI (p=0.03), but not with disease duration (p=0.65). Treatment with Interferon β showed no significant associations with brain volumes or the EDSS: 3 (23%) of the pwMS were treated with Interferon β, while 5 (62.5%) of the pwMS not on the Program were treated with Interferon β (Table 2). The mean body mass index (BMI) of pwMS following the Program (25.12) and those not following the Program (25.63; p=0.79) were similar, while the mean BMI of the controls was 27.7 (Table 2).

### 5. Disability changes over time in the 13 pwMS who had followed the PSGT Program

**Figure 5**. shows the longitudinal EDSS assessments and blood tests (as indicated in Box 1) over time for the 13 pwMS who had CCIs similar to controls (Fig. 4) after having participated in sequential research studies. Since they were diagnosed before entering the PSGT study, their baseline disability status was inferred from their neurological reports (open circles). Black circles indicate actual EDSS measurements at different time points. Biochemical assessments at these times included iron parameters, vitamin B12, serum folate, vitamin D, and cholesterol. Supplementation with iron, vitamin B12, and vitamin D was recommended in cases of deficiency, while high cholesterol was preferably addressed with lifestyle changes (See Box 1). Folate deficiency required higher intake of folate-rich food

**Figure 4.**
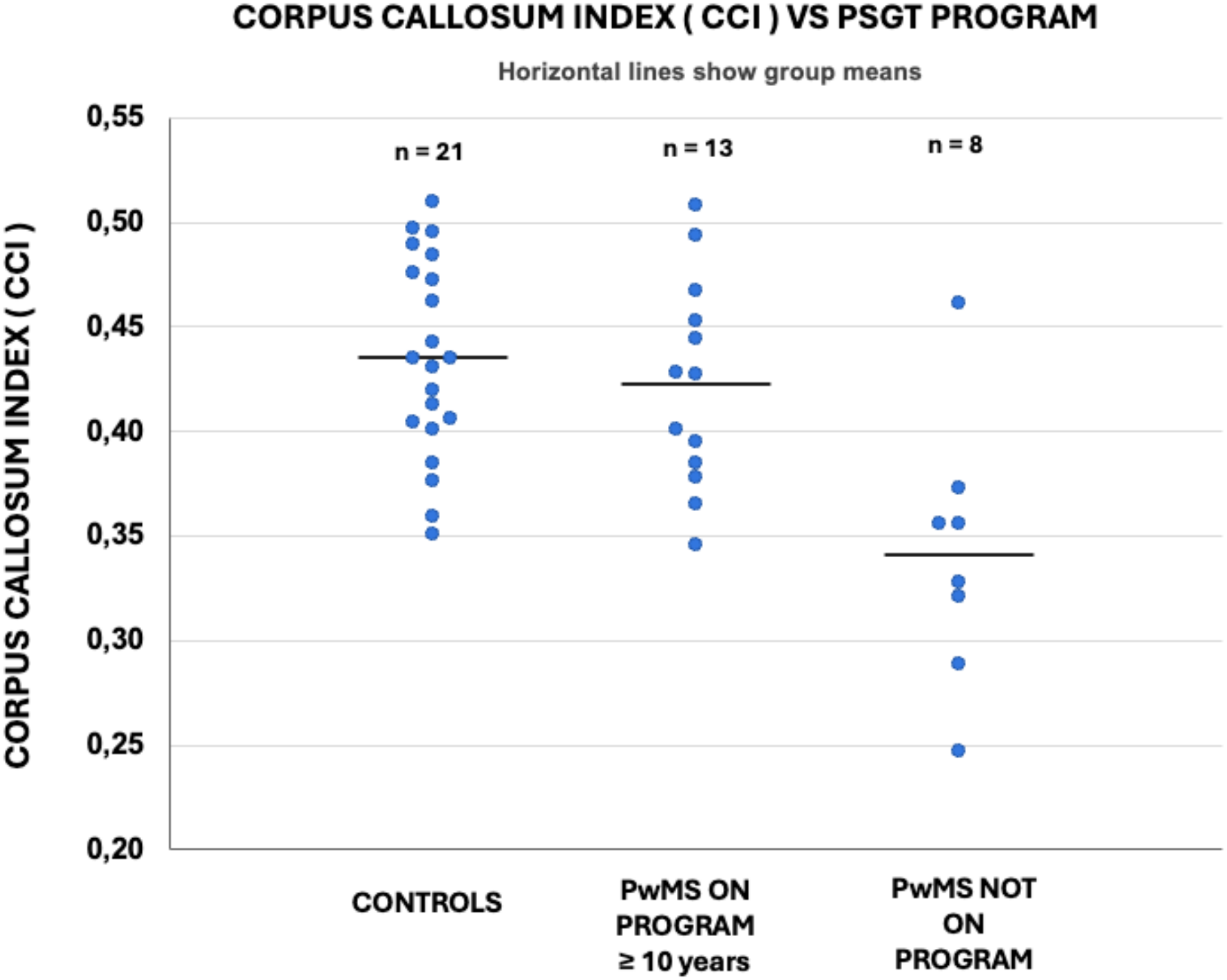
Corpus callosum index (CCI) in people with MS and Controls. Mean CCI values in pwMS who had followed the PSGT program (0.422) were similar to those of the controls (0.435; p=0.58). In contrast, pwMS who had not followed the Program demonstrated significantly lower mean CCI values (0.341) than Controls (p<0.001)

## Discussion

This study found a significant inverse association between CCI and disability measures by EDSS, supporting the utility of CCI as a surrogate marker of brain volume in MS. Participants who had followed PSGT-guided lifestyle intervention for 10 years or longer had CCI values comparable to healthy controls and lower disability scores than participants who did not follow the Program. These findings suggest that long-term lifestyle interventions may be associated with preservation of brain volume and reduced disability accumulation in MS.

In the present study, we used the CCI as a surrogate marker for measuring brain volumes in MS (Figueira et al. 2007). The CCI offers several advantages as a research and clinical tool, as it is more practical to obtain than whole-brain volume measurements. It is a straightforward two-dimensional measurement that can be calculated from standard MRI scans within minutes without costly processing power, specialized software, or extensive neuroanatomical expertise (Figueira et al. 2007). Measurements of the CCI in MS show excellent inter-rater reliability and intra-rater reproducibility, with intra-class coefficients exceeding 0.90. (Granberg et al. 2015; Van Schependom et al. 2016). Furthermore, the CC is the largest fiber tract in the brain, plays a central role in interhemispheric communication, and is frequently affected by MS pathology (Ozturk et al. 2010, Yaldizli et al. 2014). Cognitive deficits and reduced information processing speed are closely associated with CC atrophy, and CCI measurements often demonstrate stronger associations with cognitive outcomes than whole brain volume measurements (Sotgiu et al. 2022). As a neuroimaging marker, the CCI therefore represents a practical, sensitive, and specific method for assessing neurodegeneration in MS (Van Schependom et al. 2016). The strong inverse association between CCI and EDSS observed in this study further supports its utility as a surrogate marker of disability-related brain volume loss.

The disparity in disease outcomes in MS has long been an unexplained puzzle (DeLuca et al. 2007). Some people with MS remain minimally disabled for decades, whereas others experience relentless progression. We previously proposed the hypothesis that disability progression may be slowed down or reversed when pwMS are encouraged to implement lifestyle interventions aimed at maintaining and expanding myelin integrity (van Rensburg et al. 2021a). Since a hypothesis requires empirical testing, subsequent studies were undertaken to gather evidence supporting or refuting this proposition. In the present study, participants who had followed the PSGT Program for 10 years or longer exhibited CCI values comparable to healthy controls and lower disability scores than participants who did not follow the program. Fig. 5 further demonstrates favourable long-term EDSS trajectories in these individuals.

**Figure 5.**
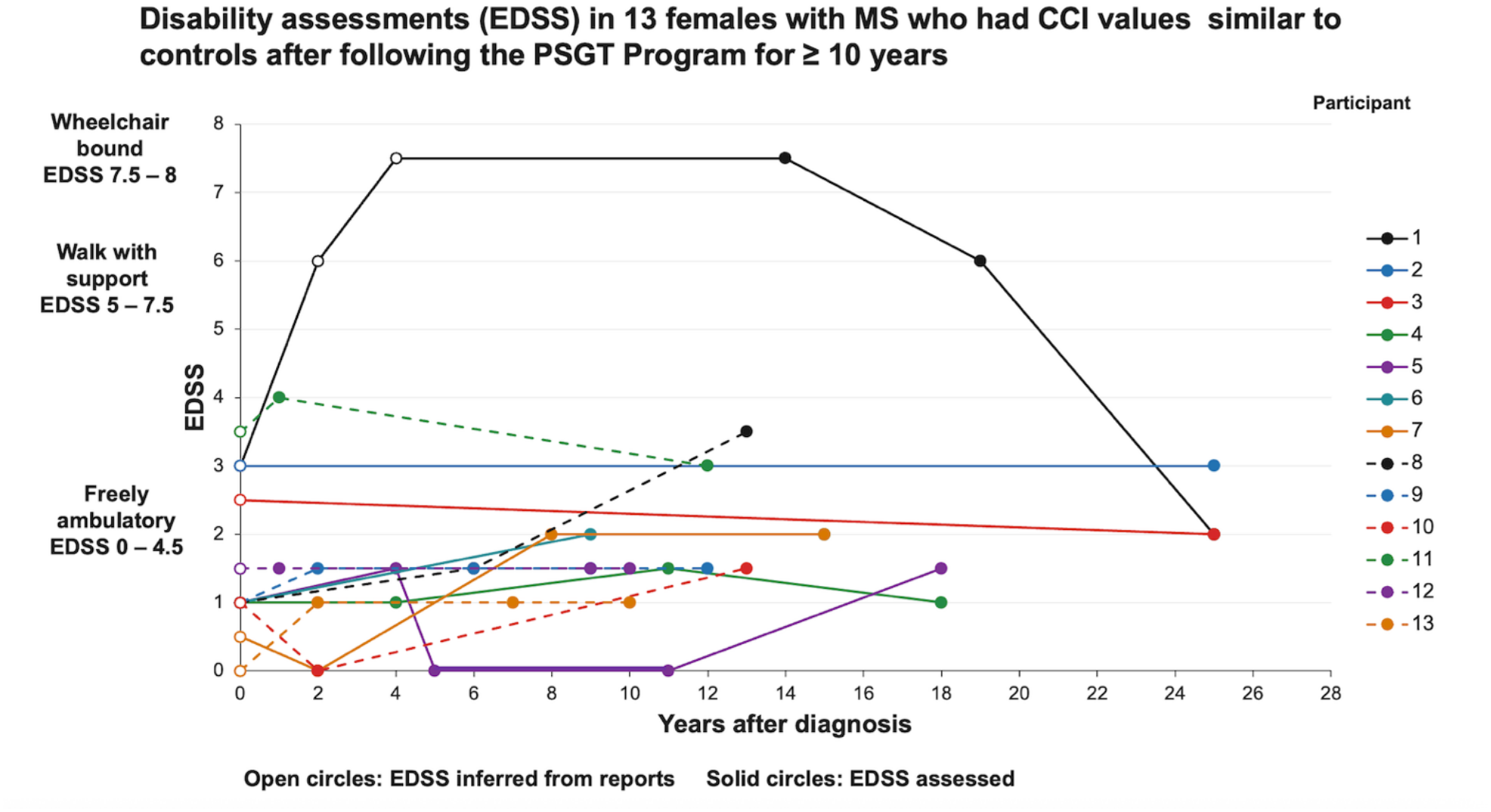
Disability assessments (EDSS) in 13 females with MS who had CCI values similar to controls after following the PSGT Program (Box 1) for 10 years or longer. Participants 2 and 3 received iron supplementation soon after diagnosis, and their EDSSs remained 2 and 3, respectively, until the MRI study in 2018-2019. Patient 1 deteriorated rapidly after diagnosis and became wheelchair-bound. At follow-up, her iron parameters were very low. Although she took other nutrients, such as evening primrose oil, she did not take iron due to gastric discomfort. At subsequent follow-up, very low iron was again measured, and this time we insisted that she take iron supplements. She found an iron supplement that dissolves in the mouth, bypassing the gastric system. Four years later, her EDSS was 6.0 (she walked with support), and at the MRI study in 2018 it was 2.0, with free ambulation. From 2004 onward, all pwMS entering the research studies had EDSS assessments and blood tests, with subsequent supplementation if required, together with lifestyle intervention as described in Box 1. EDSS Range: 0 - 4.5: pwMS in this range are fully ambulatory; 5 - 7.5: require walking assistance; 7.5 - 8: wheelchair-bound; 8 - 10: bed-bound.

Support for the hypothesis that improved health behaviour may contribute to better outcomes in MS has also been reported by other investigators. Randomized controlled trials of MS dietary interventions have provided evidence of preventing disability and alleviating fatigue (Snetselaar et al. 2023; Titcomb et al. 2023) (Box 1). Inflammatory challenges over time are strongly associated with changes in brain volume and cognitive function (Sotgiu et al. 2022; O’Donovan et al. 2021; Ghasemi et al. 2017; Van Hijfte et al. 2022). Lifestyle-related factors such as smoking, sleep deprivation, sedentary activity, and poorly controlled metabolic conditions contribute to systemic inflammation and oxidative stress (Brandstadter et al. 2019). A reduction in cumulative risk factors may therefore decrease the overall burden of inflammatory activity, metabolic stress, vascular injury, and impaired recovery. Over time, this may contribute to better cognitive and physical functioning, greater independence, and slower rates of brain atrophy (Kuhlmann et al. 2023). Risk factors for MS disability can directly or indirectly increase inflammatory activity, and reducing their impact may result in fewer lesions and relapses, and less accumulated injury over time (Jaftha et al. 2024).

The PSGT Program (Box 1) enables the transition of risk stratification from the population level to the individual by integrating clinical, biochemical, genetic, and lifestyle data into a personalized report (Johannes et al. 2023). The findings of the present study are consistent with our previous observation showing improved disability outcomes and lower lesion volumes in participants following PSGT-guided intervention (Jaftha et al. 2024). Together, these findings suggest that preservation of brain volume may be an important factor associated with reduced disability in MS.

### Strengths of the study

The strengths of the study include the use of the CCI as a practical and inexpensive MRI-derived surrogate marker of brain volume, the exceptionally long follow-up period of more than 10 years, the inclusion of a clinically meaningful outcome measure (EDSS), and the use of an age-matched control group. An additional strength is that the study reflects a real-world clinical setting in which participants voluntarily implemented lifestyle interventions over an extended period. The findings that participants who followed the PSGT Program had CCI values similar to healthy controls may be important and contribute to the growing literature regarding lifestyle interventions in MS.

### Limitations of the study

There are several limitations to the study, including the observational design and the small sample size that preclude definitive causal inference. Since the participants were not randomized, causality cannot be inferred. The pwMS who followed the Program voluntarily chose to do so when they entered the research study from 2003 onwards, which could have created selection bias and reverse causation. It is not possible to know whether the two groups differed before entering the PSGT Program, as baseline MRI scans and CCI measurements were unavailable; therefore, preservation of brain volume over time cannot be directly demonstrated. Indirectly, EDSS assessments over time did show benign disability outcomes over more than 10 years in pwMS following the Program. Furthermore, the study included only female participants, which may limit the generalizability of the findings to males with MS.

## Conclusion

The findings of this study support the potential value of personalized lifestyle interventions as part of a comprehensive approach to brain health in MS. The observed association between preserved CCI values and lower disability highlights the importance of investigating modifiable factors that may influence neurodegeneration. Future longitudinal studies incorporating serial CCI measurements and larger participant cohorts are required to determine whether lifestyle interventions contribute to long-term preservation of brain volume and neurological function.

## Box 1 The Pathology-supported Genetic Testing (PSGT) Program for people with MS (pwMS)

The aim of the Pathology-supported genetic testing (PSGT) MS Program is firstly to identify the risk factors for disability progression relevant for the individual (Table 1), by systematically obtaining the required information followed by lifestyle intervention. All interventions are aimed at improving myelin synthesis and repair by the myelin-producing oligodendrocytes. In this Program, pwMS are encouraged to take control of their own well-being by teaching them what steps they have to take to prevent disability progression (van Rensburg et al. 2021a; 2021b).

**Table 1.** Checklist for identifying individualized risk factors for MS disability.

|  | Y/N |
|---|---|
| **DEFICIENCIES** |  |
| Iron deficiency |  |
| Vit B12/folate deficiency (impaired methylation metabolism) |  |
| Vit D deficiency |  |
| Antioxidant deficiency (<5 fruits/veg intake per day) |  |
| Unsaturated fat deficiency (low intake) |  |
| Exercise (low physical activity) |  |
| **AGGRAVATORS** |  |
| Smoking |  |
| Current |  |
| Previous |  |
| Saturated fat (high intake) / high cholesterol |  |
| Oxidative stress / environmental toxins |  |
| Chronic infections such as Epstein-Barr virus (EBV) |  |
| Allergies / food intolerance |  |
| Psychological stress |  |

### Data collection

The information for the checklist is obtained by requesting the blood tests listed in Table 2 and completing a Questionnaire for each individual (Table 3):

**Table 2.** Blood tests requested at regular intervals.

| **Pathology Test** | **Decision Values** |
|---|---|
| **1. Iron parameters.** |  |
| Hemoglobin | 12.5 - 15.0 (g/dL) |
| Serum iron | 12.5 - 30.0 (µmol/L) |
| Transferrin | 2.0 - 3.6 (g/L) |
| Tf saturation % | 25 - 50 (%) |
| Ferritin | 45 - 291 (µg/L) |
| **2. Methylation metabolism** |  |
| Vitamin B12 | 350 - 1000 (ng/L / pmol/L) |
| Serum folate | > 45 (µg/L / nmol/L) |
| Homocysteine | 3.5 - 7 (µmol/L) |
| **3. Inflammation** |  |
| C-reactive protein (CRP) | 0.0 - 5.0 (mg/L) |
| Vitamin D | 40 - 100 (ng/mL) |
|  | 100 - 250 (nmol/L) |
| **4. Lipid metabolism** |  |
| Total cholesterol | < 5 (mmol/L) |
|  | < 200 (mg/dL) |

Blood test results should be within the Decision Values range for optimal myelination as published previously (van Rensburg et al. 2021b). Values that are too low or too high are alleviated by appropriate dietary/lifestyle changes (Table 3) or supplementation (Table 4). Since the blood concentrations change over time, it is advisable to repeat the tests regularly so that supplementation can be adjusted accordingly.

### Questionnaire

**Table 3.**
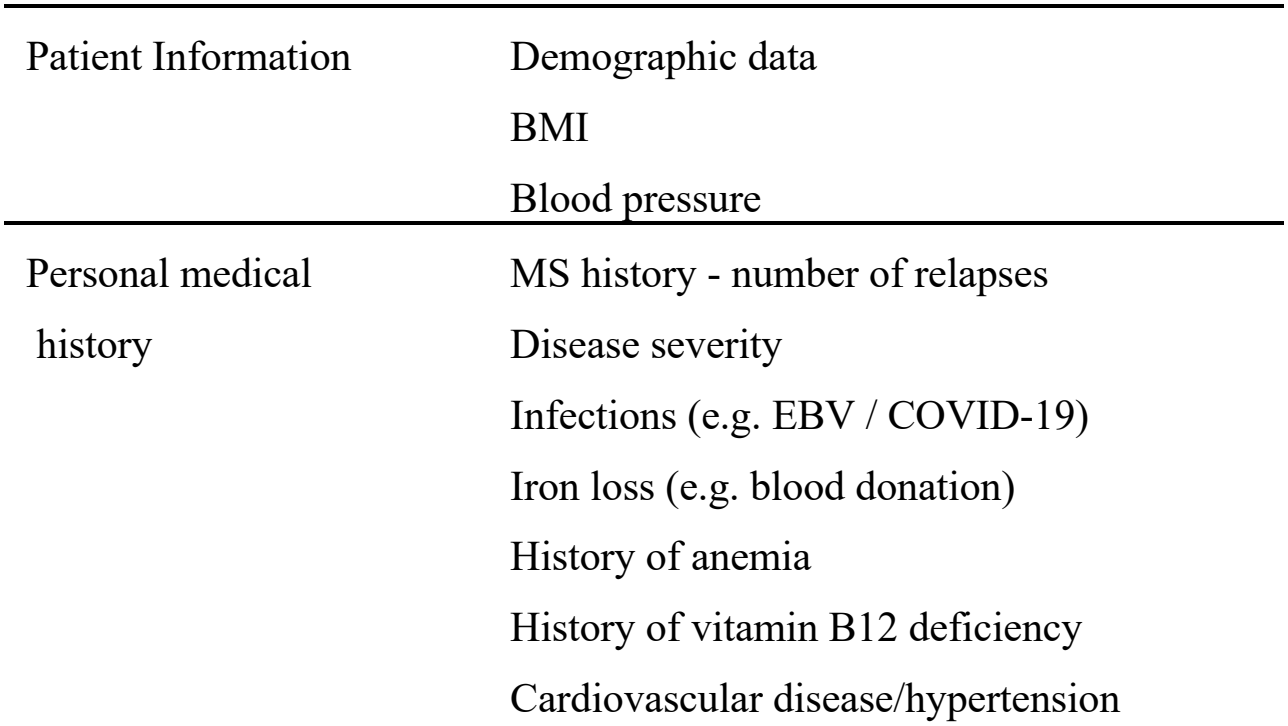
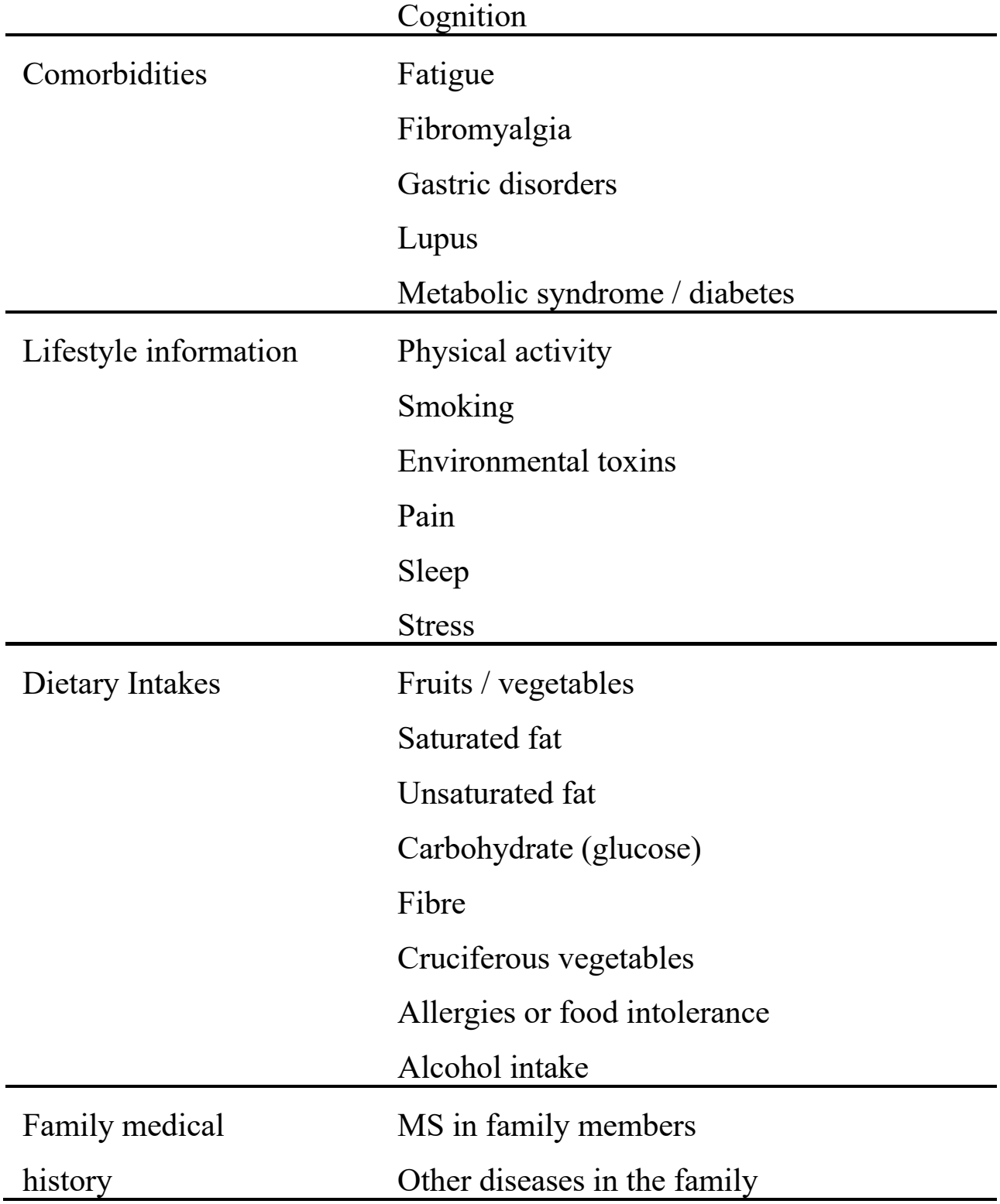
Summary of the Questionnaire for identifying lifestyle-related risk factors. The full Questionnaire is available on www.gknowmix.com or on a mobile app (Kotze et al. 2023).

### Lifestyle Intervention

#### Nutritional Supplementation

The PSGT Program promotes the Rapha Regimen, personalized supplementation that aims to alleviate any deficiencies identified with the blood tests. Also included are low concentrations of a wide variety of nutrients that are essential for production and maintenance of myelin: Amino acids are necessary to build proteins; vitamins and minerals are required for the function of enzymes that synthesize myelin, while essential fatty acids and lecithin are included as components of myelin. Regarding the mineral micronutrients such as copper and selenium, there is a fine balance between too little to support myelin synthesis and excessive amounts that are toxic (Zirngibl et al. 2022; Socha et al. 2017; Socha et al. 2014; Hadrup and Ravn-Haren 2023). Our research studies have provided evidence of improved function associated with the Rapha Regimen supplements (van Rensburg et al. 2006a; van Rensburg et al. 2021b; Johannes et al. 2023).

**Table 4.**
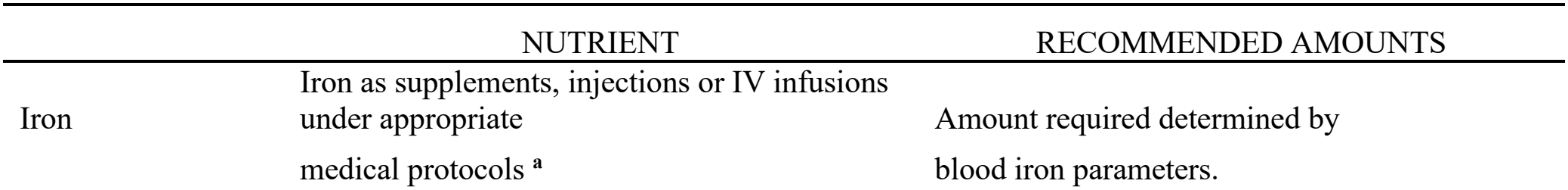
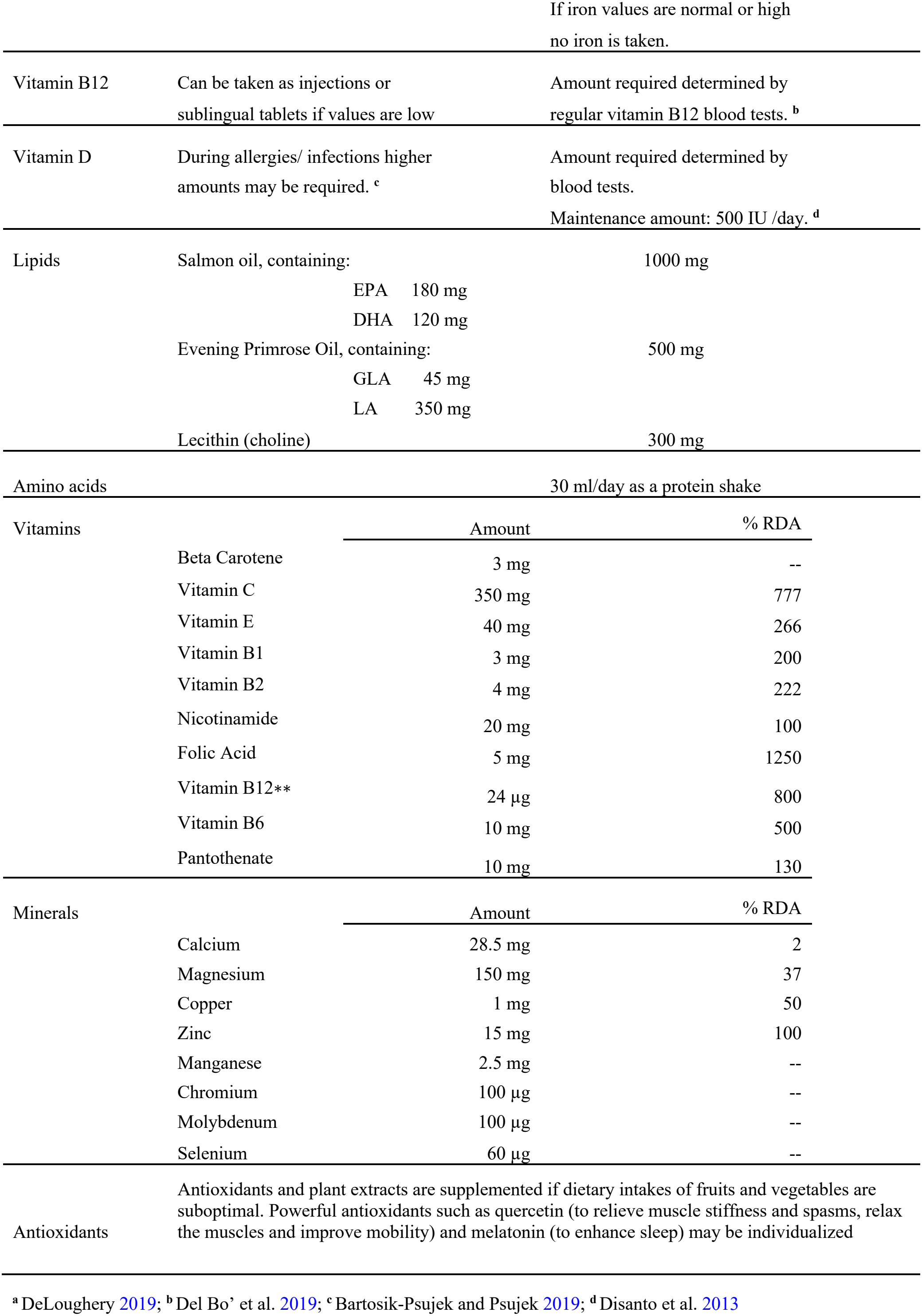
The Rapha Regimen.

|  | NUTRIENT |  | RECOMMENDED AMOUNTS |
|---|---|---|---|
| Iron | Iron as supplements, injections or IV infusions under appropriate medical protocols **<sup>a</sup>** |  | Amount required determined by blood iron parameters.<br>If iron values are normal or high no iron is taken. |
| Vitamin B12 | Can be taken as injections or sublingual tablets if values are low |  | Amount required determined by regular vitamin B12 blood tests. **<sup>b</sup>** |
| Vitamin D | During allergies/ infections higher amounts may be required. **<sup>c</sup>** |  | Amount required determined by blood tests.<br>Maintenance amount: 500 IU /day. **<sup>d</sup>** |
| Lipids | Salmon oil, containing: |  | 1000 mg |
|  |  | EPA 180 mg |  |
|  |  | DHA 120 mg |  |
|  | Evening Primrose Oil, containing: |  | 500 mg |
|  |  | GLA 45 mg |  |
|  |  | LA 350 mg |  |
|  | Lecithin (choline) |  | 300 mg |
| Amino acids |  |  | 30 ml/day as a protein shake |
| Vitamins |  | Amount | % RDA |
|  | Beta Carotene | 3 mg | -- |
|  | Vitamin C | 350 mg | 777 |
|  | Vitamin E | 40 mg | 266 |
|  | Vitamin B1 | 3 mg | 200 |
|  | Vitamin B2 | 4 mg | 222 |
|  | Nicotinamide | 20 mg | 100 |
|  | Folic Acid | 5 mg | 1250 |
|  | Vitamin B12** | 24 µg | 800 |
|  | Vitamin B6 | 10 mg | 500 |
|  | Pantothenate | 10 mg | 130 |
| Minerals |  | Amount | % RDA |
|  | Calcium | 28.5 mg | 2 |
|  | Magnesium | 150 mg | 37 |
|  | Copper | 1 mg | 50 |
|  | Zinc | 15 mg | 100 |
|  | Manganese | 2.5 mg | -- |
|  | Chromium | 100 µg | -- |
|  | Molybdenum | 100 µg | -- |
|  | Selenium | 60 µg | -- |
| Antioxidants | Antioxidants and plant extracts are supplemented if dietary intakes of fruits and vegetables are suboptimal. Powerful antioxidants such as quercetin (to relieve muscle stiffness and spasms, relax the muscles and improve mobility) and melatonin (to enhance sleep) may be individualized |  |  |

**<sup>a</sup>** DeLoughery 2019; **<sup>b</sup>** Del Bo’ et al. 2019; **<sup>c</sup>** Bartosik-Psujek and Psujek 2019; **<sup>d</sup>** Disanto et al. 2013

### Diet

PwMS are encouraged to change their diet to one of the three published diets for MS, which have provided evidence of preventing disability and alleviating fatigue (Titcomb et al. 2023; Snetselaar et al. 2023). They are the Mediterranean Diet (Katz Sand et al. 2023), the Swank Low Saturated Fat Diet (Swank and Goodwin 2003), and the Wahls Modified Paleolithic Diet (Wahls et al. 2021). All three of these diets promote high nutrient intakes by eating more fresh fruit and vegetables, encouraging home cooking, avoiding ultra-processed foods containing additives, sugar, preservatives, and high saturated fat, and taking reputable nutritional supplements. The Mediterranean Diet promotes a high intake of olive oil, while the Swank Diet promotes a high intake of unsaturated fats instead of saturated fat. The Wahls Paleolithic Diet aims to exclude foods that may cause allergies or food intolerance.

The PSGT Program similarly promotes the following: Eating at least 5 portions of fruit and vegetables daily that contain many antioxidants not available in supplements (Wu et al. 2004); daily intake of cruciferous vegetables associated with reduced risk of chronic diseases (Ferrarini et al. 2012; Boivin et al. 2009) and avoiding saturated fats because they increase cholesterol, block blood vessels (Swank and Grimsgaard 1988) and inhibit energy production in mitochondria (García-Ruiz et al. 2014). Myelin synthesis is energy-dependent and therefore needs enough iron, as well as all the components of the folate-vitamin B12-methionine methylation system, amino acids (for the proteins) and essential (unsaturated) fatty acids (for the lipids). Myelin-producing oligodendrocytes synthesize cholesterol for their own use and do not utilize cholesterol from the circulation (Morell and Jurevics 1996; van Rensburg et al. 2012). Lowering high cholesterol is preferably accomplished by following a low saturated fat-high fibre diet, since statins may inhibit remyelination by oligodendrocytes (Miron et al. 2009).

### Physical activity and sleep

Even if nutrient intake is sufficient, it won’t do much good if the nutrients can’t reach the oligodendrocytes via the bloodstream. Most of the MS-associated white matter lesions form in parts of the brain where the blood flow is slower due to very thin blood vessels (Martinez Soza and Smith 2017). PwMS are encouraged to increase their physical activity in order to increase blood flow. Many studies have shown associations of exercise with lower disability. Being active also improves sleep, which is important since toxins are cleared from the brain by the glymphatic system during sleep (Plog and Nedergaard 2018). Compromised sleep time enhances fatigue.

### Smoking and environmental toxins

Smoking is one of the biggest drivers of MS diagnosis and progression due to oxidative enhancement of inflammation and therefore has to be avoided at all costs (Caliri et al. 2021; Davis et al. 2014). This includes active and passive smoking. Environmental toxins such as poisons for plants and insects also have to be avoided.

### Stress mitigation

In MS, the underlying stressors are the unusual symptoms in the body and the diagnostic process that reveals white matter lesions in the brain, which lead to fear of loss and future coping. The stress is rooted in reality; therefore, reassurance is required that not all pwMS become disabled and that there are protective mechanisms available to ensure their future well-being. Elevated attentional bias to a perceived threat may perpetuate anxiety (Carlson and Fang, 2022). Physiologically, cortisol levels are increased, which depletes antioxidants (van Rensburg et al. 2006b) and inhibits methylation by depleting S-adenosylmethionine (SAMe) (Goldstein 2010). Acute and prolonged anxiety exacerbate inhibition of myelin synthesis, enhancing fatigue, despair, and helplessness through the “Disability Trap” (van Rensburg et al. 2021a). The PSGT Program provides a way out by providing the information needed to understand the risk factors that pertain to the individual and how to mitigate them, which turns despair into hope. Concomitantly, pwMS are encouraged to implement proven stress-management techniques such as turning attention to meditation (Lee et al. 2017), including meditation on Bible verses on the power of thankfulness (Carothers 1970; Carothers 1980). PwMS are encouraged to change how they perceive the MS diagnosis as something that they can overcome and consequently experience personal growth.

### Genetic testing

In MS, no single gene causes the disease. Instead, different genetic variants may interact with epigenetic factors to predispose individuals to MS. The environmental factors mentioned in Table 1 may influence genetic susceptibility to trigger the condition. There is a familial predisposition, but even in identical twins, if one of the twins has MS, the other twin’s lifetime risk is only 25-30%, emphasizing the role of the environment. The human leukocyte antigen variant *HLA-DRB1*15:01,* which is the strongest known genetic risk factor for MS diagnosis (DeLuca et al. 2007), is also influenced by environmental factors, having a paradoxical effect on disability progression depending on the population and epigenetic factors such as smoking and vitamin D levels (Maghbooli et al. 2026).

In our research, genetic testing has provided evidence that variants in metabolic pathways may influence MS progression, emphasizing that the underlying gene-environment cumulative risk is modifiable and that outcomes must be monitored. For example, when pwMS are followed up over time, it becomes apparent that some biochemical deficiencies are not alleviated by once-off supplementation, leading to a suspicion of underlying genetic variations (van Toorn et al. 2010). Some variants could lead to severe deficiencies of iron, vitamin B12, and vitamin D. Using Whole Exome Sequencing (WES), genetic variants were identified leading to inhibition of iron uptake (*TMPRSS6* and *TF*), while *CUBN* variants were found that lead to the excretion of iron, vitamin B12, and vitamin D in urine by the kidneys; *SLC25A37* variants that inhibit iron transport into mitochondria and *COQ3* variants that inhibit the synthesis of Coenzyme Q10 in mitochondria (van Rensburg et al. 2019).

Other genetic variants were identified that could also lead to iron dysregulation: A case study showed a link between MS and porphyria-like symptoms in a female with MS who found that iron supplementation improved the symptoms of both porphyria and MS (Rooney et al. 1999). Variants in *NRAMP2* indicated inhibition of iron release from macrophages in pwMS (Kotze et al. 2001). A lack of clinical manifestation of hemochromatosis was found in pwMS who had HFE variants, suggesting that an unidentified variant caused inhibition of iron uptake that could override hemochromatosis in MS (Kotze et al. 2006). This variant was later discovered to be *TMPRSS6* (Moremi et al. 2018).

A genetic variant associated with obesity was found to lead to inhibition of methylation metabolism: the fat mass and obesity-associated (*FTO*) gene rs9939609 A-allele was associated with significantly raised homocysteine levels (p=0.003) in pwMS (Davis et al. 2014). Furthermore, a lipid transporter, *FABP2* rs1799883 (2445G>A, A54T), which favours increased absorption of saturated fatty acids, was found to stratify the risk of disability progression in pwMS who had a low dietary unsaturated fatty acid intake (Johannes et al. 2023).

## Data Availability

The data that support the findings of this study are available upon reasonable request from the corresponding author. The data are not publicly available due to privacy or ethical restrictions.

## Acknowledgements

The authors thank all participants in the MS Project. We acknowledge the MS Care Trust Cape Town, South Africa, for their support.

## Author contributions

All authors contributed to the study conception and design. Merlisa Kemp recruited the participants. Mariaan Jaftha performed the MRIs and calculated the CCI. Penelope Engel-Hills supervised the study. Clint Johannes performed the EDSS assessments for the present study. The first draft of the manuscript was written by Susan J van Rensburg and all authors commented on previous versions of the manuscript. Ronald van Toorn reviewed and confirmed the diagnosis of each participant and revised the manuscript. Martin Kidd performed the statistics and oversaw the figures drawn by Copilot. All authors read and approved the final manuscript.

## Declarations

### Use of AI

No writing assistance or AI program was used to write this article. AI was used to verify facts, access references, and format the Reference List. Figure 3 was drawn using Statistica and Figures 4 and 5 were made by Copilot using the raw data, with supervision by our Statistician.

